# Sentiment and Sex in Online Isotretinoin Discourse: A Cross-Sectional Analysis of the r/Accutane Subreddit

**DOI:** 10.64898/2026.11.27.26369158

**Authors:** Sammy Alomar, Gowri Vadmal

## Abstract

**Background:** Isotretinoin is the most effective therapy for severe acne, yet concerns persist regarding adverse effects. Increasingly, patients form treatment expectations on social media without clinician input. While female patients report greater quality-of-life impairment from acne and face specific regulatory requirements like iPLEDGE, no study has examined whether online isotretinoin sentiment differs by sex.

**Objective:** To characterize sentiment, demographics, and side-effect content in top-engaged r/Accutane posts and test whether sentiment differs by author sex.

**Methods:** In this cross-sectional analysis, we evaluated 101 unique highest-ranked posts of all time on r/Accutane using a 14-variable codebook covering demographics, clinical context, side effects, and non-mutually exclusive binary sentiment (positive, negative, neutral, anxious). Sex-sentiment associations were analyzed using Fisher exact tests and Firth-penalized logistic regression.

**Results:** Authors were female (49.5%), male (21.8%), or unidentifiable (28.7%). Posts primarily shared personal experiences (79.3%) or memes (22.8%). Sentiment was predominantly positive (81.2%), followed by negative (32.7%), anxious (9.9%), and neutral (6.9%). Side effects appeared in 33.7% of posts, mostly dermatologic (13.9%). Among sex-identifiable posts (n = 72), sentiment did not significantly differ between female and male authors (positive: 98.0% vs. 95.5%, p = 0.52; negative: 26.0% vs. 18.2%, p = 0.56).

**Conclusions:** Top r/Accutane posts portray a predominantly positive narrative regardless of sex, rarely highlighting teratogenicity, psychiatric risks, or lab monitoring. Dermatologists should validate online success stories while proactively counseling on side effects, psychosocial distress, and sex-specific requirements.

## Introduction

Acne vulgaris, a chronic inflammatory disorder of the pilosebaceous gland, is one of the most common skin conditions affecting the global population^1,2^. Beyond its cutaneous manifestations, acne is consistently associated with depression, anxiety, social withdrawal, and impaired quality of life burdens that are frequently underestimated in routine clinical practice^3,4^. Acne treatments include topical benzoyl peroxide, retinoids, antibiotics like oral doxycycline, oral contraceptives, and isotretinoin, commonly known by its previous brand name ‘Accutane’^1^.

Isotretinoin is a retinoid derived from vitamin A, and is an effective treatment for severe acne such as acne vulgaris^5^. It is widely regarded as the gold standard for its long-term disease-modifying effects^1^. It works by shrinking sebaceous glands and decreasing inflammatory cytokines, acting as an anti-inflammatory^5^. However, isotretinoin has been at the center of a longstanding public debate regarding psychiatric safety, teratogenicity, and other adverse effects^1,3,4^. Patients describe a range of side effects including dry skin, purging, gastrointestinal symptoms, musculoskeletal issues, and psychosocial effects stemming from both the underlying acne and isotretinoin treatment^5–8^.

Patients increasingly turn to social media platforms to seek and share health information, particularly for visible conditions such as acne. Reddit, an anonymous community discussion forum with over 70 million daily active users, hosts disease-specific communities, including r/Accutane and r/acne. These forums are places where patients exchange treatment experiences, discuss side effects, and seek peer support, in an unmoderated space away from clinics and doctors. Prior work using natural language processing of Reddit dermatology forums identified isotretinoin as a dominant topic of patient engagement^9^. Similarly, analysis of TikTok videos about isotretinoin demonstrated that the most popular videos highlighted dramatic improvement with discussion of side effects, particularly negative psychiatric and mental health effects^10–12^.

Sex is a well-established modifier of both the lived experience of acne and the pharmacologic experience of isotretinoin, yet its influence on how patients express that experience online has never been characterized. On the disease side, a consistent and somewhat paradoxical literature demonstrates that female patients tend to have less clinically severe acne than male patients while simultaneously reporting greater impairment in quality of life, higher levels of stigmatization, and higher levels of anxiety, depression, and stress^13,14^. On the treatment side, the isotretinoin experience itself differs by sex: male sex is a recognized risk factor for relapse and is often associated with longer or higher cumulative-dose courses^2^, whereas female patients navigate teratogenicity-driven contraceptive and monthly-testing requirements under iPLEDGE and face sex-specific adverse effects such as isotretinoin-associated menstrual irregularities^2,5^.

Despite these two convergent bodies of evidence, no study has examined whether the sentiment expressed in online isotretinoin discourse differs by sex. Prior Reddit dermatology research has established isotretinoin as a dominant topic of patient engagement and demonstrated the feasibility of extracting insight from these forums^9^, but has not stratified the sentiment of that discourse by patient sex. This represents a specific clinically consequential gap: if the psychosocial burden of acne and the tolerability of isotretinoin both vary by sex in the clinic, it is plausible that the sentiment of patients discussing the drug online varies by sex as well. This variation may be relevant to counseling and adherence in clinic when prescribing and following up with a patient on isotretinoin.

Understanding what patients say on platforms such as Reddit is not peripheral to clinical practice; it addresses a documented blind spot in dermatologic care. Clinician-rated acne severity correlates poorly with patient-reported quality of life, and patients frequently report that their emotional and psychosocial concerns go unrecognized or unaddressed during clinical encounters^15,16^. Reddit provides an anonymous and large-volume record of exactly these concerns and captures the patient’s voice outside the constraints of the clinic visit^9^. Insight into the dominant narratives and emotional tone circulating online, and how they differ by sex, equips clinicians to anticipate patient concerns and counsel proactively.

This study aims to conduct a cross-sectional analysis of top posts from the r/Accutane subreddit, quantifying sentiment, demographics, and side effects. We seek to characterize the sentiments of posts and examine whether sex plays a role in online isotretinoin discourse.

## Methods

### Study Design and Data Collection

Posts were identified from the r/Accutane subreddit, a public online community where users discuss experiences with isotretinoin. The r/Accutane subreddit is one of the largest medication-specific forums on Reddit, with around 56,000 weekly visitors, and 2,700 weekly posts and comments. The 104 highest-ranked posts of all time on r/Accutane, as determined by the subreddit’s native “Top” sorting filter (all-time), were selected for inclusion. This sampling approach was chosen to capture the posts with the greatest community engagement and visibility, under the assumption that highly upvoted content is most representative of the discourse and information that reaches the largest number of prospective and current isotretinoin patients. For each post, the following engagement metrics were recorded at the time of data extraction: date posted, number of upvotes, and total number of comments. All included posts were written in English. Post sampling continued until coders noticed substantial repetition and similar posts.

Duplicated posts by the same author were excluded from final analysis. 101 posts were included in the final analysis.

### Variable Coding

The 104 posts were qualitatively coded using information from each post, including text and images. The codebook captured 14 variables spanning post characteristics (post type), patient demographics (age, sex), clinical context (indication, dose, teratogenic concerns), and content themes (side effects mentioned, type of side effect, sentiment, mentions of dermatologist involvement, iPLEDGE program references, lab/monitoring mentions, information source, and presence of misinformation or unsupported claims). Post type classifications included personal experience, meme, reassurance, rant, and other. Sentiment was assigned based on the “tone(s)” the author expressed in the post, and included choices for positive, negative, neutral, and anxious. Coders were allowed to select multiple categories per post. We included a variable for labs and monitoring due to the current AAD guidelines that for patients undergoing treatment with isotretinoin, monitoring of LFTs and lipids should be considered^1^. All variables, descriptions, and classification standards are included in Supplementary Table 1.

### Interrater Reliability

To assess interrater reliability before dividing the posts, two coders independently coded a subsample of 30 posts. Agreement between coders was quantified using raw percent agreement and Cohen’s kappa (κ), which corrects for the level of agreement expected by chance alone^17,18^. Kappa values were interpreted using the benchmarks proposed by Landis and Koch, where values of 0.81-1.00 indicate “almost perfect” agreement, 0.61-0.80 “substantial agreement”, 0.41-0.60 “moderate agreement”, 0.21-0.40 “fair agreement”, and values below 0.20 indicate “slight” or “no agreement” beyond chance^19^. According to these guidelines, the calculated agreement was “strong” to “almost perfect” for the majority of coded variables (κ = 0.46-1.00), including sex, dose, indication, side effects mentioned, post type, sentiment, type of side effect, and iPLEDGE mentions (Table 1). Two variables, teratogenic concerns (κ = 0.37) and mention of labs/monitoring (κ = 0.00), showed weaker chance-corrected agreement despite high raw percent agreement (90.0% and 96.7%). This divergence reflects a known limitation of kappa called the “kappa paradox” when nearly all posts in a certain category are coded identically, which restricts the variance available for chance-correction and can yield low kappa values even when raw agreement is high^17,18,20^. Statistical methods have shown that when variables have lower kappa values but high percent agreement, percent agreement can be used in place of kappa as a measure of reliability^17,18^. Since both variables had a raw agreement greater than 80%, the coding was deemed reliable^21^. After subsample coding and calculation of reliability, discrepancies were resolved through discussion and consensus between coders before full-sample coding. Both then coded 37 posts each independently.

**Table 1:** Interrater Reliability: Cohen’s Kappa and Percent Agreement among the subsample of 30 posts coded independently. Interpretation labels follow Landis & Koch (1977): <0 poor, 0.00–0.20 slight, 0.21–0.40 fair, 0.41–0.60 moderate, 0.61–0.80 substantial, 0.81–1.00 almost perfect.

| Coded Variable | n | % Agreement | Cohen's Kappa | Interpretation |
|---|---|---|---|---|
| Post Type | 30 | 90.00% | 0.845 | Almost perfect |
| Age | 30 | 96.70% | 0.651 | Substantial |
| Sex | 30 | 100.00% | 1 | Perfect |
| Indication | 30 | 96.70% | 0.923 | Almost perfect |
| Side Effects Mentioned | 30 | 93.30% | 0.864 | Almost perfect |
| Type of Side Effect | 10 | 80.00% | 0.722 | Substantial |
| Teratogenic Concerns | 30 | 90.00% | 0.366 | Fair |
| Sentiment: Positive | 30 | 93.33% | 0.8148 | Almost perfect |
| Sentiment: Negative | 30 | 93.33% | 0.8305 | Almost perfect |
| Sentiment: Neutral | 30 | 90.00% | 0.6087 | Substantial |
| Sentiment: Anxious | 30 | 96.67% | 0 | Slight |
| Treatment Regret | 30 | 100.00% | N/A* | — |
| Considering Discontinuation | 30 | 100.00% | N/A* | — |
| Mentions Dermatologist | 30 | 93.30% | 0.464 | Moderate |
| Mention iPLEDGE | 30 | 93.30% | 0.714 | Substantial |
| Mention Labs/Monitoring | 30 | 96.70% | 0 | None (beyond chance)† |
| Info Source | 30 | 90.00% | 0.593 | Moderate |
| Dose | 30 | 100.00% | 1 | Perfect |

\*Kappa is undefined: both coders assigned the same single category to every double-coded post (no variability), so there is no chance-agreement baseline to correct against.
†Despite high raw agreement, kappa is near zero due to the low base rate of the "yes" category, which limits chance-correction reliability for skewed variables.

### Statistical Analysis

#### Descriptive Statistics

A total of 104 posts were coded, and 3 were removed because of duplication or repeat posting, yielding a final database comprising 101 posts. Descriptive statistics (means, standard deviations, frequencies) were calculated for all post type, sentiment, side effect, and engagement variables (Table 2). Coder 1’s analysis for the subsample of 30 posts was used in the overall sample analysis.

**Table 2:** Descriptive Statistics across the 101 coded posts for each variable in the codebook, with means and standard deviations when applicable.

| **Variable** | **Mean (SD) / Distribution (n=101)** |
|---|---|
| **Upvotes** | 755.6 (331.6) |
| **Comments** | 62.9 (41.2) |
| **Post Type** | Personal experience: 69.3% (n=70)<br>Meme: 22.8% (n=23)<br>Rant: 3% (n=3)<br>Reassurance: 1% (n=1)<br>Other: 4% (n=4) |
| **Age** | Yes: 1% (n=1)<br>No: 99% (n=100) |
| **Sex** | Female: 49.5% (n=50)<br>Male: 21.8% (n=22)<br>N/A: 28.7% (n=29) |
| **Indication** | Acne: 75.2% (n=76)<br>Rosacea: 1% (n=1)<br>Not mentioned: 23.8% (n=24) |
| **Side Effects Mentioned** | Yes: 33.7% (n=34)<br>No: 66.3% (n=67) |
| **Type of Side Effect** | Dermatologic: 13.9% (n=14)<br>Multiple/all: 11.9% (n=12)<br>Something else: 3% (n=3)<br>Musculoskeletal: 2% (n=2)<br>Psychologic: 1% (n=1)<br>N/A: 68.3% (n=69) |
| **Teratogenic Concerns** | Yes: 3% (n=3)<br>No: 97% (n=98) |
| **S: Positive** | Yes: 81.2% (n=82)<br>No: 18.8% (n=19) |
| **S: Negative** | Yes: 32.7% (n=33)<br>No: 67.3% (n=68) |
| **S: Neutral** | Yes: 6.9% (n=7)<br>No: 93% (n=94) |
| **S: Anxious** | Yes: 9.9% (n=10)<br>No: 90.1% (n=91) |
| **Mentions Dermatologist** | Yes: 5% (n=5)<br>No: 95% (n=96) |
| **Mentions iPledge** | Yes: 5.9% (n=6)<br>No: 94% (n=95) |
| **Mentions labs/monitoring** | Yes: 1% (n=1)<br>No: 99% (n=100) |
| **Info Source** | None: 93.1% (n=94)<br>Pamphlet: 3% (n=3)<br>Doctor: 3% (n=3)<br>Personal Experience: 1% (n=1)<br>Reddit: 1% (n=1) |
| **Misinformation or Unsupported Claim** | Yes: 0% (n=0)<br>No: 100% (n=101) |
| **Dose** | Yes: 23% (n=23)<br>No: 77% (n=78) |

#### Fisher Tests

Associations between poster sex and each categorical sentiment outcome were first assessed with Fisher exact tests, which provide valid inference for the small and zero-count cells present in several sex and sentiment tables where asymptotic chi-square approximations are unreliable^22^.

#### Logistic Regression

The association between sex and each sentiment outcome was then estimated using Firth-penalized logistic regression, implemented with the *logistf* package. Firth’s penalized logistic regression was used instead of a simple logistic regression because of small sample size and rare events in the sentiment models^22,23^. The primary exposure was poster sex, with a binary outcome for each sentiment. For each model, odds ratios with 95% profile-penalized-likelihood confidence intervals are reported, with female posters as the reference category.

## Results

Interrater reliability was assessed on a subsample of 30 double-coded posts. Agreement was “substantial” to “almost perfect” for the majority of variables analyzed in this paper, including side effects mentioned (93.3% agreement, κ = 0.864), type of side effect (80.0%, κ = 0.722), and sex (100%, κ = 1.000). Teratogenic concerns showed only “fair” agreement (90.0% agreement, κ = 0.366). All categories of sentiment showed high percent agreement (90.0-96.67%), but there was more variability with Cohen’s kappa, which ranged from 0 to 0.8148.

Of the 101 posts analyzed, 76 (75.2%) referenced acne as the indication for isotretinoin treatment, 24 (23.8%) did not specify an indication, and 1 (1%) referenced rosacea (Table 2). Sex was disclosed or inferable in 72 posts (71.3%), while age was rarely mentioned, appearing in only 1 post (1.0%). Dose was referenced in 23 posts (23%).

Of the post types, a vast majority were personal experiences (79.3%), followed by memes (22.8%), with a small number of rants (3%), reassurances (1%), and others that didn’t fall into the previously mentioned categories (4%).

Side effects were mentioned in 34 of 101 posts (33.7%). Among posts referencing side effects, the type of side effect was most commonly dermatologic (14 posts), followed by multiple/overlapping side effect categories (12 posts), other/unclassified effects (3 posts), musculoskeletal effects (2 posts), and psychological effects (1 post). Teratogenic concerns were referenced infrequently, appearing in only 3 of 101 posts (3%) (Table 2).

Sentiment was predominantly positive across the sample, with 82 posts (81.2%) coded as positive, 33 (32.7%) as negative, 10 (9.9%) as anxious, and 7 (6.9%) as neutral (Table 2).

Of the 101 posts, 50 (49.5%) were authored by a self-identified female user, 22 (21.8%) by a self-identified male user, and 29 (28.7%) could not be attributed to a sex (“n/a”). The n/a group was overwhelmingly composed of memes and other non-personal post types and is therefore reported as a content-type proxy rather than as a sex category; the primary sex comparison was restricted to the 72 sex-identifiable posts (male vs female) (Table 2).

Positive sentiment dominated among sex-identifiable posts, with no meaningful separation between female and male authors (49/50 [98.0%] vs 21/22 [95.5%]). Negative sentiment appeared in 13/50 (26.0%) of female posts versus 4/22 (18.2%) male posts, and anxious sentiment in 4/50 (8.0%) female versus 3/22 (13.6%) male posts. Neutral sentiment was absent among all sex-identifiable posts (0/50 female, 0/22 male) and occurred only in the n/a group (7/29 [24.1%]) (Figure 1).

**Figure 1:**
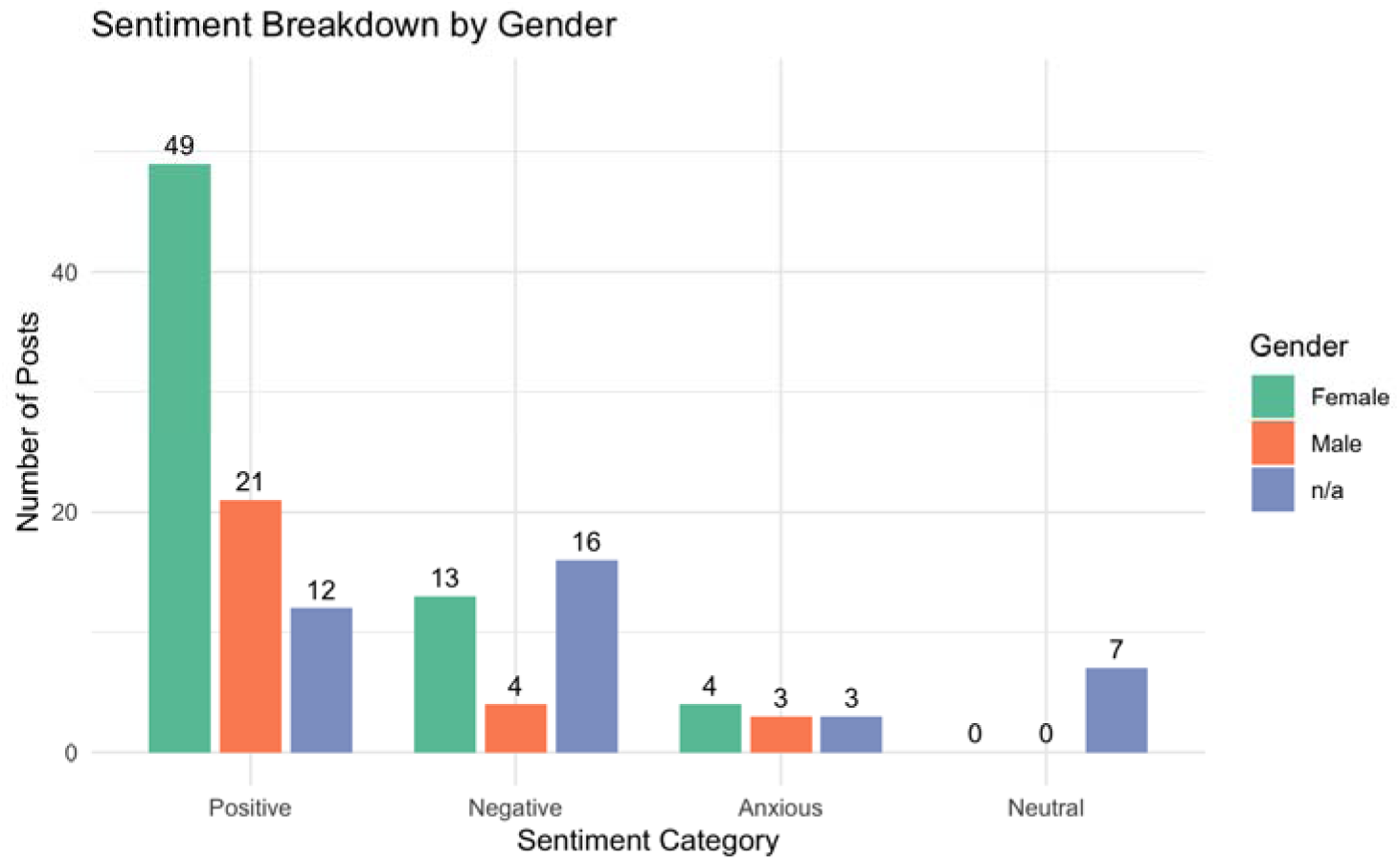
Post counts across sentiment categories by gender group. Grouped bar chart depicting total post frequency for Female, Male, and n/a (unspecified) categories across Positive, Negative, Anxious, and Neutral sentiments. Values above each bar report raw post counts.

For Fisher’s exact tests, male posts exhibited similar odds of expressing positive sentiment when compared to posts by females (OR = 2.33, 95% CI = [0.14, 39.09], p = 0.521) and negative sentiment (OR = 1.58, 95% CI = [0.45, 5.54], p = 0.559), but the association was not significant. Similarly, male posts had slightly lower odds of expressing anxiety, though this association was not statistically significant (OR = 0.55, 95%CI = [0.11, 2.70], p = 0.668). Neutral sentiment could not be formally modeled due to zero observed counts among categorized male and female posts (Figure 2, Supplementary table 3).

**Figure 2:**
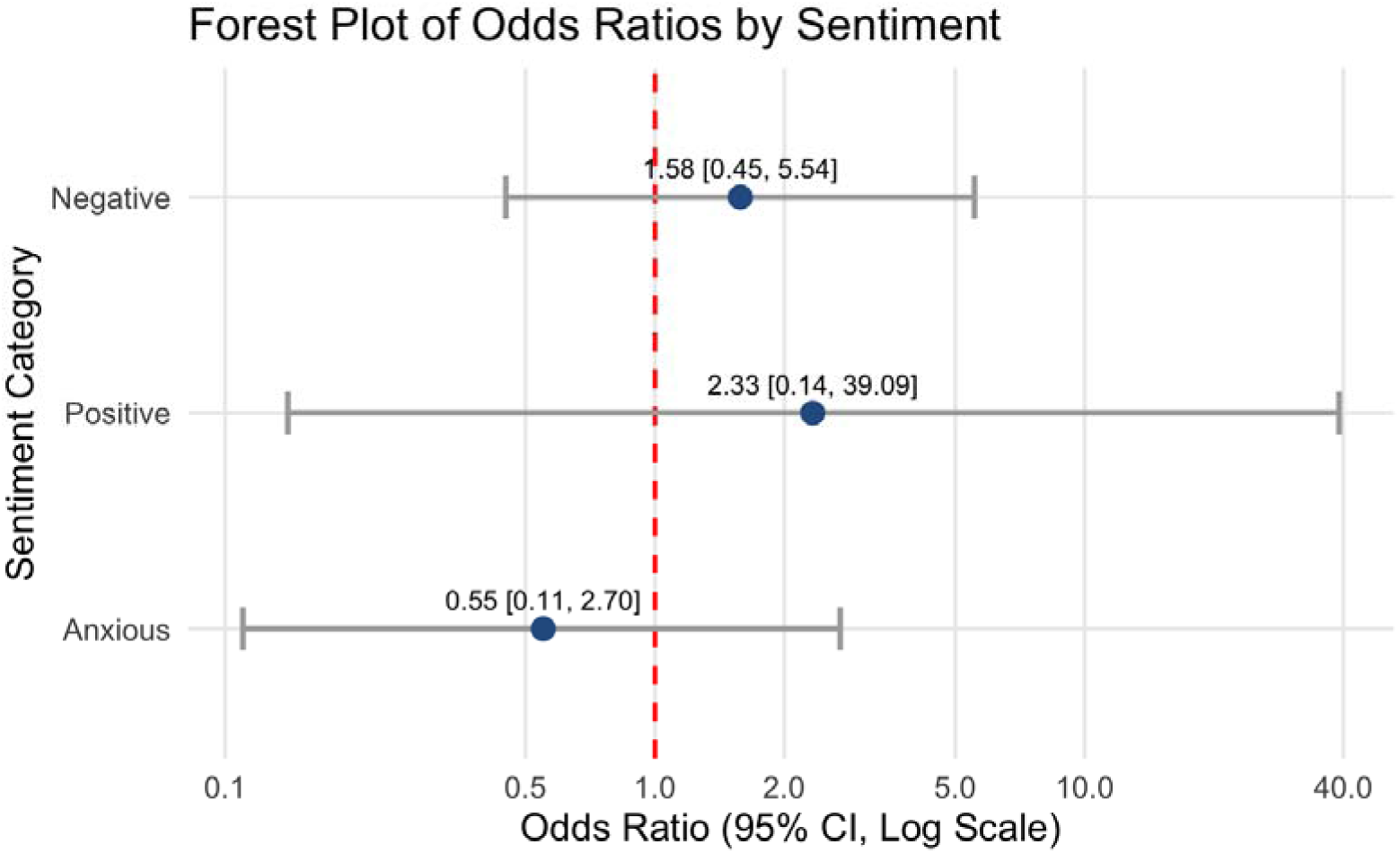
Odds ratios (95% CI) of post sentiment categories. Comparison of male vs. female posts (reference line at OR = 1.0) plotted on a logarithmic scale. Error bars show 95% confidence intervals.

The Firth’s penalized logistic regression models used female as the reference category and included the n/a group as a separate level. Consistent with the exact tests, the male-versus-female odds ratios were non-significant for every sentiment outcome, with wide intervals reflecting the small sex-identifiable sample (Supplementary Figure 1, Supplementary Table 4).

Across both the exact tests and the penalized regression, no sentiment category differed significantly between male and female authors, and all sex odds ratios were accompanied by wide confidence intervals consistent with limited power. As the n/a group reflects post type rather than author sex, results relating to that group should not be interpreted as a sex gradient.

## Discussion

This cross-sectional analysis of the 101 most highly engaged posts on r/Accutane yielded two principal findings. First, the emotional tone of top isotretinoin discourse is overwhelmingly positive: 81.2% of posts expressed positive sentiment, dominated by before-and-after transformations and gratitude narratives, while negative, neutral, and anxious sentiment were comparatively uncommon. Second, and contrary to our a priori hypothesis, sentiment did not differ by author sex. Across both Fisher exact tests and Firth-penalized logistic regression, no sentiment category showed a significant difference between sexes, and every effect estimate was accompanied by wide confidence intervals crossing the null. The only statistically significant odds ratios involved the “n/a” group, which was composed almost entirely of memes and other non-personal post types; these reflect content format rather than author sex and should not be read as a sex gradient.

### The gap between clinic and community

This work is important as it reveals the gap between the clinic and the community. Clinician-rated acne severity correlates only weakly with patient-reported quality of life^15,16^, and patients frequently report that their emotional and psychosocial concerns go unrecognized during the visit. Reddit offers an anonymous, high-volume record of precisely those concerns, captured outside the constraints of a clinical encounter^9^. Characterizing what patients actually say in that space, along with what they do not say is therefore directly relevant to anticipatory counseling, expectation-setting, and treatment support.

### Reconciling a sex-neutral online narrative with a sex-patterned clinical literature

Our null finding for sex is notable precisely because the clinic-based literature is not null. A consistent and somewhat paradoxical body of evidence shows that female acne patients tend to have less clinically severe disease yet report greater quality-of-life impairment, higher stigmatization, and higher anxiety than male patients^13,14^. While present in the clinic, our analysis showed an absence of a sex difference in online sentiment with some limitations. With only 22 sex-identifiable male posts and sentiment categories as sparse as neutral (zero sex-identifiable posts) and anxious (seven posts), the analysis was underpowered to detect anything but a large effect, and the wide intervals are not definitive evidence of equivalence. Beyond power, the r/Accutane “Top” filter selects for the content the community most rewards (triumphant transformation posts) which may compress the emotional range and mute the sex-patterned distress documented in validated clinic instruments. In other words, the platform may be surfacing a success-weighted narrative that is shared across sexes rather than the full distribution of lived experience.

### The dominant narrative is one of transformation, not fear

The positivity we observed aligns with, and extends, prior social-media work. Analyses of the “Accutane Check” TikTok trend found that the most-liked videos almost exclusively depicted dramatic acne improvement, with side effects relegated largely to the comments^10^. Our data show the same engagement-driven optimism in a text-based, longer-form forum, reinforcing that the publicly amplified isotretinoin story is predominantly one of efficacy and relief. This has a double edge for clinicians. On one hand, a visible culture of successful outcomes may reduce stigma and mitigate the fear and uncertainty that deter patients from initiating an effective therapy. On the other, it risks skewing expectations: side effects were mentioned in only a third of posts, teratogenic concerns in 3%, and laboratory or monitoring issues in 1%, meaning the most engaged content systematically under-represents the counseling points, mucocutaneous dryness, lipid and transaminase monitoring, potential psychiatric disturbances, and iPLEDGE obligations that structure safe prescribing ^2,8^. Dermatologists aware of this asymmetry can proactively temper expectations and manage the discordance patients may feel when their own course is harder than the transformations they have seen online.

### Limitations

Several limitations bound these conclusions. The sample was restricted to a single subreddit and to all-time “Top” posts, a sampling frame that favors highly upvoted, visually dramatic content and is not representative of the full r/Accutane discourse, let alone the broader patient population. Sex was disclosed or inferable in only 71.3% of posts, and the resulting sex-identifiable sample (50 female, 22 male) limited statistical power, particularly for rare sentiment categories; the sparse neutral and anxious cells produced separation-driven estimates that are directional at best. Age was essentially never reported, precluding adjustment for a known modifier of both acne burden and neuropsychiatric risk. Finally, the cross-sectional, observational design captures a snapshot of public expression, not the private experience or clinical trajectory of any poster, and cannot establish causation.

### Future directions

These findings motivate several next steps. Larger samples drawn across multiple filters and across related forums would improve power and capture the fuller emotional range, including the distress signals that validated clinic instruments detect in female patients. Natural language processing applied at scale could move beyond human-coded categorical sentiment toward continuous sentiment and emotion modeling, enabling the detection of smaller sex effects and temporal dynamics across a treatment course. Most actionably, pairing online sentiment data with clinic-collected patient-reported outcome measures would test directly whether the optimistic online narrative diverges from patients’ own validated quality-of-life scores.

## Author Contributions

Conceptualization, G.V., S.A.; Data curation G.V., S.A.; Formal analysis G.V., S.A.; Methodology G.V., S.A.; Project administration, G.V., S.A.; Resources, G.V., S.A.; Supervision, G.V., S.A.; Validation, G.V., S.A.; Visualization, G.V., S.A.; Roles/Writing - original draft, G.V., S.A.; Writing - review & editing, G.V., S.A.;

## Data Availability

The data analyzed in this study were obtained from publicly available forums on reddit.com and reddit.com/r/Accutane/

## Institutional Review Board Statement

This study was granted an institutional review board exemption by Creighton University (Omaha, NE, USA) due to its use of publicly available posts on Reddit.com.

## Consent to Participate Statement

Reddit is an anonymous online public forum. Therefore, there is no necessity for individual participant consent.

