## Supplementary Materials for "Sentiment and Sex in Online Isotretinoin Discourse: A Cross-Sectional Analysis of the r/Accutane Subreddit"

Supplementary table 1: Codebook used for data collection from posts, and possible categories under each variable. We chose representative posts for each post type and sentiment that match the criteria we used for categorization.

| **Variable** | **Options** | **Determinants for Description Assignment** | **Representative Posts (2 per category, 1 from each of us)** |
| --- | --- | --- | --- |
| **Post Type** | Personal Experience | Personal Experience: User shows before and after pictures, shares their journey and personal experiences | Example 1: ACCUTANE DOES WONDERS BEFORE AND AFTER 5 1/2 MONTH PROGRESS, https://www.reddit.com/r/Accutane/comments/ink48j/accutane_does_wonders_before_and_after_5_12_month/ Example 2: 91 days in,<https://www.reddit.com/r/Accutane/comments/1ae5dw8/91_days_in/> |
|  | Reassurance | Reassurance: User explicitly reassures audience about accutane treatment. | Example 1: it does get better,<https://www.reddit.com/r/Accutane/comments/1tap5ed/it_does_get_better/>, |
|  | Rant | Rant: User displays anger and grievances about accutane treatment, or complains about side effects. | Example 1: Those that have been blessed with good skin just don't fucking get it, https://www.reddit.com/r/Accutane/comments/gaal25/those_that_have_been_blessed_with_good_skin_just/, Example 2: this packaging makes me want to kill myself more than the medicine itself, https://www.reddit.com/r/Accutane/comments/ussbbk/this_packaging_makes_me_want_to_kill_myself_more/ |
|  | Meme | Meme: User made a meme about accutane or related topics. | Example 1: *Isotretinoin intensifies*, https://www.reddit.com/r/Accutane/comments/b5fiyr/isotretinoin_intensifies/, Example 2: No fun allowed, https://www.reddit.com/r/Accutane/comments/apss61/no_fun_allowed/ |
|  | Other | Other: Anything not able to fit in the previous categories. | Example 1: Let's please take a moment to thank this man Dr. Gary Peck, thanks to his research now we have Isotretinoin as a cure for acne. 👏👏, https://www.reddit.com/r/Accutane/comments/cz6myu/lets_please_take_a_moment_to_thank_this_man_dr/, Example 2: once my skin is clear it will be over for you bitches, https://www.reddit.com/r/Accutane/comments/ukreij/once_my_skin_is_clear_it_will_be_over_for_you/ |
| **Age** | Yes, No | Marked yes if user has explicitly stated their age. Marked no otherwise. |  |
| **Sex** | Male, Female, Unspecified | Gender identity was judged based on photos or explicitly stated in the post |  |
| **Indication** | Acne, Rosacea, Not mentioned | Indication was assigned based on post information or photos. |  |
| **Side Effects Mentioned** | Yes, No | Marked yes if user has posted about side effects. Marked no otherwise. |  |
| **Type of Side Effect** | Psychologic, Dermatologic, Gastrointestinal (GI), Musculoskeletal (MSK), Ocular, Something else, Multiple/All, N/A | Determined through explicit content from the post. Dermatologic side effects included purging, skin skin, dryness, etc. |  |
| **Teratogenic Concerns** | Yes, No | Marked yes if any mention of iPledge, teratogenic effects, or pamphlet warnings. Marked no otherwise. |  |
| **Sentiment** | Positive | Positive: post was positive about medication and effects, with no negative comments. | Example 1: ACCUTANE DOES WONDERS BEFORE AND AFTER 5 1/2 MONTH PROGRESS, https://www.reddit.com/r/Accutane/comments/ink48j/accutane_does_wonders_before_and_after_5_12_month/ Example 2: 2 months into accutane vs 2 months post accutane progress, https://www.reddit.com/r/Accutane/comments/jihd0f/2_months_into_accutane_vs_2_months_post_accutane/ |
|  | Neutral | Neutral: post had no specific sentiment either positive or negative. | Example 1:Ah yes, of course. Why didn’t I think of that?, https://www.reddit.com/r/Accutane/comments/cowogu/ah_yes_of_course_why_didnt_i_think_of_that/ Example 2: Silver linings, https://www.reddit.com/r/Accutane/comments/fhk2bu/silver_linings/ |
|  | Negative | Negative: user expressed negative sentiment about medication or side effects. | Example 1: Those that have been blessed with good skin just don't fucking get it, https://www.reddit.com/r/Accutane/comments/gaal25/those_that_have_been_blessed_with_good_skin_just/ Example 2:Me after 5 gallons of water and the thickest moisturizer known to man:,<https://www.reddit.com/r/Accutane/comments/1bhxrxs/me_after_5_gallons_of_water_and_the_thickest/> |
|  | Anxious | Anxiety: user expressed anxiety about taking medication or side effects. | Example 1: When you leave the house without your 3 chapsticks, https://www.reddit.com/r/Accutane/comments/d251wp/when_you_leave_the_house_without_your_3_chapsticks/ Example 2: It actually got better, https://www.reddit.com/r/Accutane/comments/1njfrt1/it_actually_got_better/ |
| **Mentions Dermatologist** | Yes, No | Marked yes if any mention of dermatologist or doctor. Marked no otherwise. |  |
| **Mentions iPledge** | Yes, No | Marked yes if any mention of iPledge. Marked no otherwise. |  |
| **Mentions labs/monitoring** | Yes, No | Marked yes if any mention of labs or monitoring. Marked no otherwise. |  |
| **Info Source** | Google, Doctor, Reddit, Personal Experience, Word of Mouth, Pamphlet, None | Determined through explicit content from the post. Marked personal experiences if user shared their story, before and after, concerns, etc. Marked pamphlet if iPledge, pamphlet, or medication packaging was mentioned or shown in image. |  |
| **Misinformation or Unsupported Claim** | Yes, No | Marked yes if post contained misinformation or unsupported claim. Marked no otherwise. |  |
| **Dose** | Yes, No | Marked yes if user shared dosage. Marked no otherwise. |  |

Supplementary table 2: Breakdown of posts for each sentiment category by sex, marked as female, male, or not available. Note the absence of neutral posts by either sex.

|  | **Negative** | **Other** | **Total** |
| --- | --- | --- | --- |
| **Female** | 13 | 37 | 50 |
| **Male** | 4 | 18 | 22 |
| **n/a** | 16 | 13 | 29 |
| **Total** | 33 | 68 | 101 |
|  | **Positive** | **Other** | **Total** |
| **Female** | 49 | 1 | 50 |
| **Male** | 21 | 1 | 22 |
| **n/a** | 12 | 17 | 29 |
| **Total** | 82 | 19 | 101 |
|  | **Neutral** | **Other** | **Total** |
| **Female** | 0 | 50 | 50 |
| **Male** | 0 | 22 | 22 |
| **n/a** | 7 | 22 | 29 |
| **Total** | 7 | 94 | 101 |
|  | **Anxious** | **Other** | **Total** |
| **Female** | 4 | 46 | 50 |
| **Male** | 3 | 19 | 22 |
| **n/a** | 3 | 26 | 29 |
| **Total** | 10 | 91 | 101 |

Supplementary Table 3: Results of Fisher Exact Test: For sparse samples, Fisher’s Exact Test was used to generate odds ratios to determine whether there was a difference in sentiment by sex.

| **Sentiment Table** | **Female posts (%)** | **Male posts (%)** | **Odds Ratio (OR)** | **95% Confidence Interval** | **p-value** |
| --- | --- | --- | --- | --- | --- |
| **Negative** | 26 | 18.2 | 1.58 | [0.45, 5.54] | 0.5587 |
| **Positive** | 98 | 95.5 | 2.33 | [0.14, 39.09] | 0.5207 |
| **Neutral** | 0 | 0 | n/a | n/a | 1 |
| **Anxious** | 8 | 13.6 | 0.55 | [0.11, 2.70] | 0.6678 |

Supplementary Table 4: Firth’s Penalized Regression Model with Odds Ratio of Sentiment by Sex, with female as the reference category.

| **Negative Sentiment Model** | | | |
| --- | --- | --- | --- |
|  | OR | Lower 95% | Upper 95% |
| **intercept** | 0.36 | 0.1864161 | 0.6538987 |
| **male** | 0.6756757 | 0.1839612 | 2.1397265 |
| **n/a** | 3.3950617 | 1.3286169 | 8.9922859 |
| **Positive Sentiment Model** | | | |
|  | OR | Lower 95% | Upper 95% |
| **intercept** | 33 | 8.953354661 | 291.6702759 |
| **male** | 0.43434343 | 0.033797155 | 5.57671971 |
| **n/a** | 0.02164502 | 0.002235066 | 0.09904037 |
| **Neutral Sentiment Model** | | | |
|  | OR | Lower 95% | Upper 95% |
| **intercept** | 0.00990099 | 0.0000784134 | 0.0687782 |
| **male** | 2.24444444 | 0.0119825966 | 420.4582131 |
| **n/a** | 33.66666667 | 3.821860899 | 4439.78427 |
| **Anxious Sentiment Model** | | | |
|  | OR | Lower 95% | Upper 95% |
| **intercept** | 0.09677419 | 0.03150766 | 0.2286137 |
| **male** | 1.85470085 | 0.38272017 | 8.3646164 |
| **n/a** | 1.36477987 | 0.28566338 | 6.0449585 |

Supplementary Figure 1: Outcomes of Firth’s penalized logistic regression models, with female as the reference category.

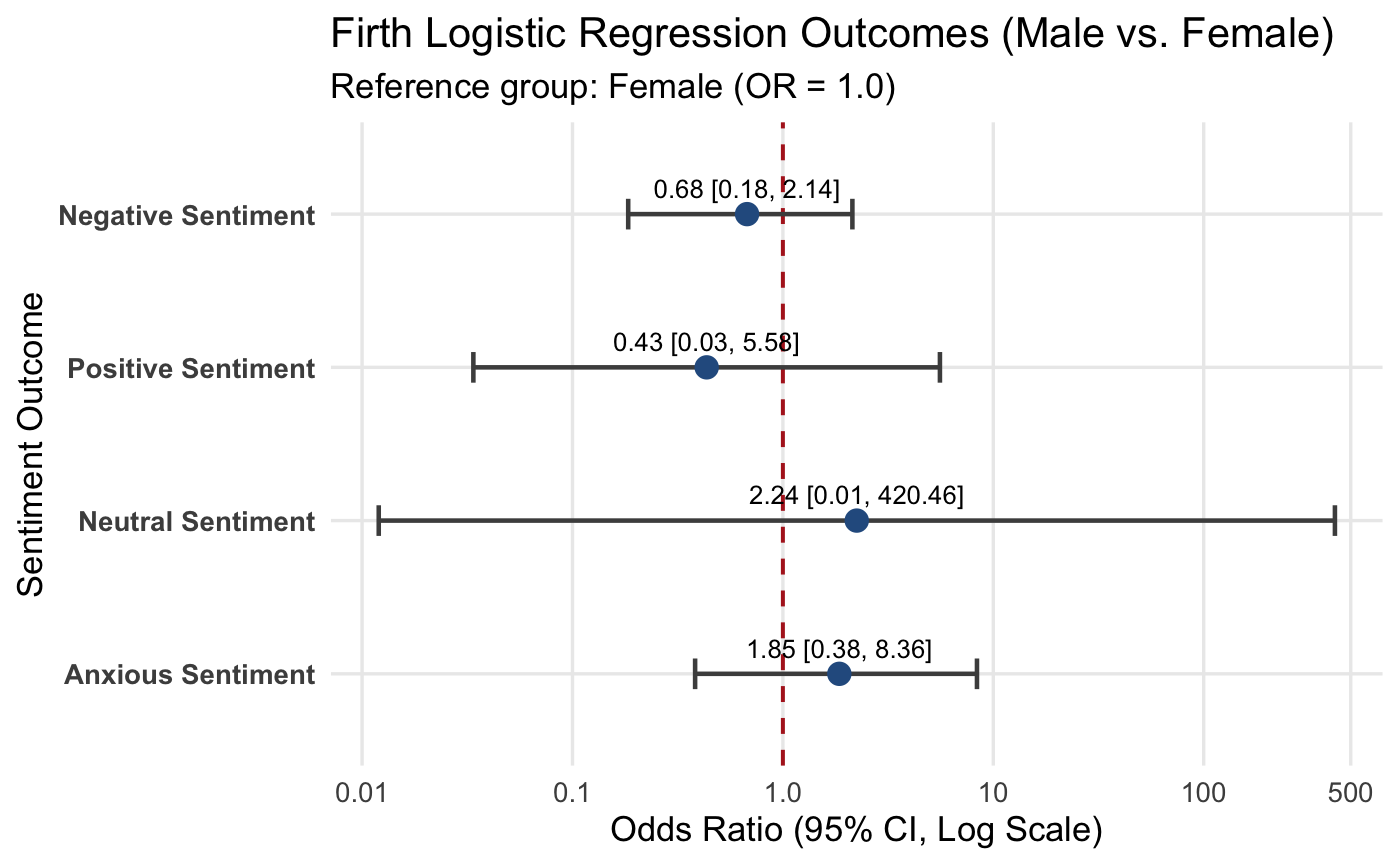
